# Diagnostic Accuracy of Six Large Language Models in Generating Differential Diagnoses for Real-World Inpatient Infectious-Disease Cases: A Comparative Study

**DOI:** 10.64898/2026.12.05.26369745

**Authors:** Agnibho Mondal, Soumendra Nath Haldar, Boudhayan Bhattacharjee, Sagnik Sur, Navin Kumar Yadav, Himadri Sekhar Bera, Bibhuti Saha

## Abstract

**Background:** Large language models (LLMs) are increasingly utilized for clinical diagnostic support; however, their proficiency in generating and prioritizing differential diagnoses in infectious disease remains to be established. We evaluated the diagnostic accuracy of six contemporary LLMs (Claude Opus 5.5, DeepSeek V4 Pro, Gemini 4 Argon, Llama 4 Maverick, OpenAI GPT-6 Astra, and Qwen 3.8 Max) using real-world inpatient cases.

**Methods:** This retrospective cross-sectional study included 50 adult patients admitted to a tertiary-care centre in India in 2024. Deidentified clinical summaries were provided to six LLMs, each prompted to generate five ranked differential diagnoses. The primary outcome was Top-5 diagnostic accuracy, defined as the inclusion of the reference diagnosis within the top five suggestions. Secondary outcomes included Top-1 accuracy for single-diagnosis cases (n=38) and Prioritized diagnostic accuracy for both single diagnosis and multiple diagnoses cases (n=50). Model performance was compared using Cochran’s Q test and pairwise McNemar tests with Holm adjustment.

**Results:** Top-5 accuracy ranged from 70% to 86% across models, with significant overall differences (Cochran’s Q = 19.257; *p* = 0.002). Single-diagnosis Top-1 accuracy ranged from 71.1% to 84.2%, with no significant overall difference (Q = 6.279; *p* = 0.28). Prioritized diagnostic accuracy ranged from 56% to 72%, with significant overall differences (Q = 12.391; *p* = 0.03). No pairwise comparisons remained significant after adjustment for multiple testing.

**Conclusions:** While LLMs frequently included the reference diagnosis among their leading suggestions, their ability to prioritize the correct diagnosis was less consistent. LLMs may serve as adjuncts for generating differential diagnoses, but further evaluations are required to establish their clinical utility.

## Introduction

Large language models (LLMs) have emerged as potential tools for clinical decision support, particularly for interpreting complex clinical information and generating differential diagnoses. While their performance on medical knowledge examinations and clinical reasoning tasks suggests potential for diagnostic medicine, the ability to generate medically plausible responses does not necessarily ensure reliable diagnostic performance in clinical practice.

Studies evaluating LLMs for differential diagnosis have yielded variable results. Shikino et al. demonstrated that ChatGPT-4 could generate broad differential diagnoses for diseases with atypical presentations. However, diagnostic concordance was higher when the correct diagnosis was considered among the top five suggestions rather than when it was required to rank first.[1] In an evaluation of complex clinical cases, Ríos-Hoyo et al. found that GPT-4 included the correct diagnosis in its differential list in approximately 68% of cases, but in only 22% cases it was able to list the correct diagnosis as the first one, which highlights the limitations in diagnostic prioritization.[2] Wang et al. compared three LLMs using 134 clinical cases across nine medical disciplines and found that differential diagnosis was the weakest-performing component of their assessment.[3] These findings show the need to evaluate both the accuracy and the prioritization of LLM-generated diagnoses.

Infectious diseases pose significant diagnostic challenges due to nonspecific clinical manifestations, overlapping syndromes, diverse microbial aetiologies, and geographical variations in disease prevalence. These complexities are particularly pronounced in tropical settings, where multiple endemic infections may present with similar clinical features. In a validation study of hospitalized patients with febrile illnesses after travel, Yelin et al. found that ChatGPT-4o identified the final diagnosis among its top three suggestions in 78% of cases while correctly predicting the most likely diagnosis in 68% cases, with performance varying across infectious etiologies.[4] Similarly, Maillard et al. evaluated ChatGPT-4 in 44 patients with bloodstream infections and found that its diagnostic concordance with infectious-disease consultants was 59% of cases. Management recommendations were considered optimal in only one case, illustrating the limitations of general-purpose LLMs in complex infectious-disease decision-making.[5]

While comparative evaluations using real-world clinical data have emerged, evidence specifically examining multiple LLMs across diverse inpatient infectious-disease presentations remains limited. Furthermore, the inclusion of a correct diagnosis within a differential list does not necessarily indicate appropriate prioritization. The distinction between standalone model performance and clinical utility is also critical; in a randomized clinical trial, Goh et al. found that providing physicians with access to an LLM did not significantly improve diagnostic reasoning compared with conventional resources.[6]

We evaluated the diagnostic performance of six contemporary LLMs in generating ranked differential diagnoses for real-world infectious-disease cases from a tertiary-care centre in eastern India. We compared the models’ ability to identify the established clinical diagnosis among their leading suggestions and compared them based on their performance.

## Methods

### Study Design and Population

This retrospective, cross-sectional diagnostic-accuracy study evaluated the performance of six LLMs in generating differential diagnoses for patients with infectious diseases. We included 50 patient records of adults (*≥* 18 years) admitted to the Department of Infectious Diseases and Advanced Microbiology, School of Tropical Medicine, Kolkata, India, in 2024. No formal sample-size calculation was performed as this was a pilot evaluation.

### Preparation of Clinical Case Summaries

Relevant information was extracted from the selected records and organized into structured clinical case summaries. These summaries included demographic characteristics, epidemiologic and exposure history, presenting symptoms and duration, clinical findings, laboratory and microbiological investigations, imaging findings, and other pertinent clinical data. Final diagnosis or specific investigations establishing final diagnosis was withheld. Patient identifiers were removed before submission to the LLMs.

### Large Language Models and Prompting

Six LLMs were evaluated: Claude Opus 5.5, DeepSeek V4 Pro, Gemini 4 Argon, Llama 4 Maverick, OpenAI GPT-6 Astra, and Qwen 3.8 Max. The models were accessed via their respective application programming interfaces (APIs) in October 2026. For all models, the temperature was set to 0 and the maximum output length to 2,000 tokens. Each model received the same de-identified clinical case summaries and a standardized set of instructions to generate exactly five distinct diagnostic entities, ranked from most likely to least likely, with a concise rationale for each. The instructions required the consideration of both infectious and non-infectious diagnoses when clinically plausible.

### Reference Standard and Outcome Measures

The final clinical diagnosis or diagnoses documented at discharge or death served as the reference standard. Three diagnostic-accuracy measures were evaluated. The primary outcome was Top-5 diagnostic accuracy, defined as the proportion of cases in which the reference diagnosis appeared among the five diagnoses generated by a model, regardless of rank. For cases with two final diagnoses, both were required to appear among the five suggestions for the case to be considered correct.

Two secondary analyses were performed. Top-1 diagnostic accuracy was assessed only in cases with a single final diagnosis; a model was successful if its first-ranked diagnosis matched the reference. Prioritized diagnostic accuracy was assessed in all 50 cases to account for patients with multiple final diagnoses. For single-diagnosis cases, success required the first-ranked model diagnosis to match the reference. For cases with two final diagnoses, both reference diagnoses had to appear among the model’s first two suggestions. Identification of only one or neither of the reference diagnoses was considered a failure. Multiple diagnosis in any patient meant two different diagnoses in this study population.

Matching between model-generated and reference diagnoses was determined by investigators based on clinical judgment. Both a correct broader diagnostic category and a correct more specific diagnostic entity were accepted as a match.

## Statistical Analysis

Statistical analyses were performed using R software, version 4.6.2 (R Foundation for Statistical Computing). For each model and outcome measure, diagnostic accuracy was expressed as the proportion of cases classified successfully, with exact 95% confidence intervals calculated using the binomial distribution. Cochran’s Q test was used to assess overall differences in diagnostic accuracy among the six models. Where the overall test was significant, pairwise comparisons were performed using McNemar’s test with continuity correction. *P* values from pairwise comparisons were adjusted for multiple testing using the Holm method. All tests were two-sided, and a *p* value *<* 0.05 was considered statistically significant. Intermodel agreement in case-level diagnostic correctness was assessed using Fleiss’ kappa for each of the three diagnostic-accuracy assessments. The proportion of cases in which all six models were simultaneously correct or incorrect was also calculated descriptively.

### Ethics Approval

The study protocol was approved by the Clinical Research Ethics Committee of the School of Tropical Medicine, Kolkata (Reference No. CREC-STM/11/24 dated May 30, 2025).

## Results

### Study Population

The study included 50 patients with a median age of 40 years (interquartile range, 29.25 to 59.25 years). There were 26 (52%) males and 24 (48%) females. Thirty-eight patients (76%) had a single final diagnosis, and 12 (24%) had two. Tuberculosis was the most frequent diagnosis, occurring in 16 (32%) cases (including those with another coexisting diagnoses). Syphilis and pyelonephritis were identified in 8 (16%) and 3 (6%) cases, respectively (Table 1).

**Table 1:** Characteristics of the Study Population (N=50)

| Characteristics |  | Median [Interquartile Range] or Count (Percentage) |
|---|---|---|
| Age (years) |  | 40 [29.25 – 59.25] |
| Sex | Male | 26 (52) |
|  | Female | 24 (48) |
| Number of Final Diagnoses | Single Diagnosis | 38 (76) |
|  | Two Diagnoses | 12 (24) |
| Individual Diagnosis | Tuberculosis | 16 (32) |
|  | Syphilis | 8 (16) |
|  | Pyelonephritis | 3 (6) |
|  | Other diagnoses | 23 (46) |

Other diagnoses comprise conditions individually represented in fewer than 5% of the study population. Disease categories may overlap because some patients had more than one final diagnosis.

#### Top-5 Diagnostic Accuracy

The primary outcome was Top-5 diagnostic accuracy, defined as the presence of the reference diagnosis among a model’s five ranked differential diagnoses. Top-5 diagnostic accuracy ranged from 70% to 86% across the six models (Figure 1). Claude Opus 5.5 and Gemini 4 Argon each achieved 86% accuracy (43 of 50 cases; 95% confidence interval [CI], 73.3 to 94.2). Qwen 3.8 Max achieved 80% (40 of 50; 95% CI, 66.3 to 90.0), OpenAI GPT-6 Astra achieved 78% (39 of 50; 95% CI, 64.0 to 88.5), and DeepSeek V4 Pro and Llama 4 Maverick each achieved 70% (35 of 50; 95% CI, 55.4 to 82.1).

**Figure 1.**
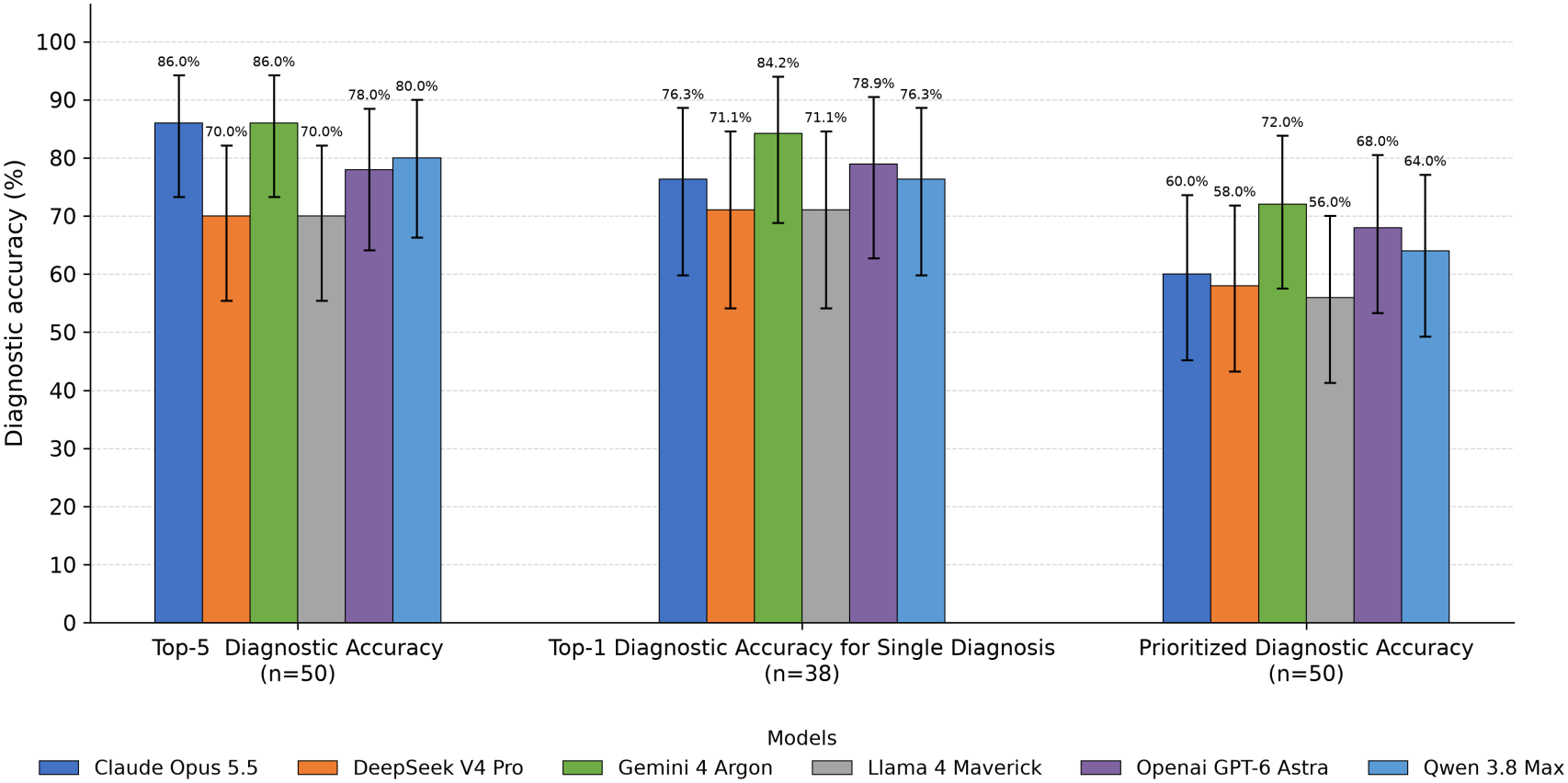
Diagnostic Accuracy of Six Large Language Models Across Three Assessments

There was an overall difference in Top-5 diagnostic accuracy among the six models (Cochran’s Q = 19.257; 5 degrees of freedom; *p* = 0.002). However, no pairwise comparisons were statistically significant after adjustment for multiple comparisons using the Holm method.

### Top-1 Diagnostic Accuracy in Single-Diagnosis Cases

Among the 38 cases with a single reference diagnosis, Gemini 4 Argon achieved the highest Top-1 diagnostic accuracy, correctly identifying the reference diagnosis in 32 cases (84.2%; 95% CI, 68.7 to 94.0). OpenAI GPT-6 Astra was correct in 30 cases (78.9%; 95% CI, 62.7 to 90.4); Claude Opus 5.5 and Qwen 3.8 Max were correct in 29 cases each (76.3%; 95% CI, 59.8 to 88.6); and DeepSeek V4 Pro and Llama 4 Maverick were correct in 27 cases each (71.1%; 95% CI, 54.1 to 84.6). The difference among the six models was not statistically significant (Cochran’s Q = 6.279; 5 degrees of freedom; *p* = 0.28).

### Prioritized Diagnostic Accuracy

Prioritized diagnostic accuracy was defined as the first-ranked diagnosis matching the reference diagnosis in single-diagnosis cases and both reference diagnoses appearing among the first two suggestions in cases with two reference diagnoses. Gemini 4 Argon achieved the highest accuracy (36 of 50 cases; 72%; 95% CI, 57.5 to 83.8), followed by OpenAI GPT-6 Astra (34 of 50; 68%; 95% CI, 53.3 to 80.5), Qwen 3.8 Max (32 of 50; 64%; 95% CI, 49.2 to 77.1), Claude Opus 5.5 (30 of 50; 60%; 95% CI, 45.2 to 73.6), DeepSeek V4 Pro (29 of 50; 58%; 95% CI, 43.2 to 71.8), and Llama 4 Maverick (28 of 50; 56%; 95% CI, 41.3 to 70.0). The difference among the six models was statistically significant (Cochran’s Q = 12.391; 5 degrees of freedom; *p* = 0.03). However, no pairwise comparisons were statistically significant after adjustment for multiple comparisons using the Holm method.

### Intermodel Agreement

Intermodel agreement in case-level diagnostic correctness, assessed by Fleiss’ kappa, was 0.603 for Top-5 diagnostic accuracy, 0.583 for Top-1 accuracy in single-diagnosis cases, and 0.671 for Prioritized diagnostic accuracy (*p <* 0.001 for all three assessments). On the Top-5 assessment, all six models correctly identified the reference diagnosis in 32 of 50 cases (64%) and failed in 3 cases (6%). For Top-1 accuracy in single-diagnosis cases, all six models were correct in 21 of 38 cases (55.3%) and failed in 4 cases (10.5%). On the Prioritized diagnostic assessment, all six models were correct in 21 of 50 cases (42%) and failed in 11 cases (22%).

## Discussion

In this study, six contemporary large language models (LLMs) were evaluated using 50 real-world inpatient cases from a tertiary-care infectious-disease centre in eastern India. Top-5 diagnostic accuracy ranged from 70% to 86%, while Prioritized diagnostic accuracy ranged from 56% to 72%. For single-diagnosis cases, Top-1 accuracy ranged from 71.1% to 84.2%. While overall differences among models were significant for Top-5 and Prioritized diagnostic accuracy, they were not significant for single-diagnosis Top-1 accuracy. However, no pairwise differences remained significant after adjustment for multiple comparisons, suggesting that no single model demonstrated statistically significant superiority over the others.

A critical distinction exists between diagnostic inclusion and prioritization. In our cohort, all six models performed better on the Top-5 assessment than on the Prioritized diagnostic accuracy, suggesting that identifying the correct diagnosis among several possibilities was more achievable than correctly prioritizing it. This aligns with findings by Ríos-Hoyo and colleagues, who reported that GPT-4 included the correct diagnosis in approximately two-thirds of cases, although the most likely diagnosis was frequently incorrect.[2] Similarly, Hirosawa and colleagues reported a Top-5 accuracy of 81% and a Top-1 accuracy of 60% for ChatGPT-4 in 52 published clinical cases.[7] Bhasuran and colleagues also observed that diagnostic accuracy varied based on the number of permitted suggestions and the availability of laboratory results.[8] Collectively, these findings highlight the distinction between generating a broad differential diagnosis and accurately ranking the most probable condition. However, comparisons across these studies should be interpreted with caution due to variations in methodology.

This distinction is particularly relevant in infectious-disease practice, where overlapping clinical presentations and diverse aetiologies complicate diagnostic reasoning. Our cases included tuberculosis, syphilis, malaria, and other infectious conditions endemic to eastern India. Previous studies have reported variable LLM performance in infectious-disease contexts. Yelin et al. found that ChatGPT-4o identified the final diagnosis among its three leading suggestions in 78% of hospitalized patients with febrile illnesses after travel but succeeded in only 68% cases when attempting to predict the most likely diagnosis.[4] Maillard et al. reported a diagnostic concordance of 59% between ChatGPT-4 and infectious-disease consultants in patients with bloodstream infections.[5] However, our study was not designed to assess diagnostic performance by specific diseases or geographic distribution. Consequently, the extent to which these models incorporate region-specific epidemiological data remains uncertain, and their performance may not generalize to all geographical settings.

While numerical differences were observed between models, pairwise comparisons did not reach statistical significance after adjustment. Fleiss’ kappa values were 0.603 for Top-5 accuracy, 0.583 for single-diagnosis Top-1 accuracy, and 0.671 for Prioritized diagnostic accuracy. These coefficients reflect agreement between models regarding case-level success or failure rather than agreement on specific diagnostic labels.

The relatively high Top-5 accuracy suggests that LLMs may assist in generating differential diagnoses; however, less consistent performance in prioritizing diagnoses limits their utility as independent diagnostic tools. Model-generated suggestions should be viewed as supplementary and interpreted alongside clinical findings, laboratory investigations, and epidemiological context. While these results suggest potential for LLMs as adjunctive diagnostic aids, their impact on clinical decision-making and patient outcomes requires prospective evaluation.

This study has several strengths, including the use of real-world inpatient cases, the evaluation of six contemporary models, the use of API access with standardized parameters, and the application of three complementary assessments. However, several limitations warrant consideration. The sample size was small and restricted to a single tertiary-care centre, which may limit generalizability. The retrospective design relied on information documented in case records. Furthermore, each model was evaluated using a single standardized prompt and a specific version accessed in October 2026. Repeated evaluations were not performed to assess the reproducibility of model outputs across multiple runs. Finally, this study assessed diagnostic accuracy but did not examine clinical outcomes or the influence of LLM assistance on physician decision-making.

Larger, prospective, multicentre studies are required to determine the generalizability and clinical utility of LLM-generated differential diagnoses in infectious-disease practice.

## Conclusion

Six contemporary large language models demonstrated reasonable Top-5 diagnostic accuracy in real-world inpatient infectious-disease cases, although their ability to prioritize the correct diagnosis was inconsistent. No model showed statistically significant superiority in pairwise comparisons. These findings suggest that LLMs may serve as adjuncts for generating differential diagnoses, but their outputs require careful clinical evaluation. Further multicentre studies are warranted to establish the generalizability and clinical utility of these models in infectious-disease practice.

## Data Availability

All data produced in the present study are available upon reasonable request to the authors.

## Use of Artificial Intelligence

Gemma 4 (Google DeepMind) was used to improve the readability and clarity of the manuscript. The authors reviewed and edited the AI-assisted content and assume full responsibility for the accuracy and integrity of the article.

## Supplementary Material

Supplementary materials are provided in a separate file and include five supplementary tables and two supplementary appendices.

## References

1. Shikino K, Shimizu T, Otsuka Y, Tago M, Takahashi H, Watari T, Sasaki Y, Iizuka G, Tamura H, Nakashima K, Kunitomo K, Suzuki M, Aoyama S, Kosaka S, Kawahigashi T, Matsumoto T, Orihara F, Morikawa T, Nishizawa T, Hoshina Y, Yamamoto Y, Matsuo Y, Unoki Y, Kimura H, Tokushima M, Watanuki S, Saito T, Otsuka F, and Tokuda Y. Evaluation of ChatGPT-Generated Differential Diagnosis for Common Diseases With Atypical Presentation: Descriptive Research. JMIR Med Educ. 2024 Jun 21; 10:e58758– e58758. doi: 10.2196/58758

2. Ríos-Hoyo A, Shan NL, Li A, Pearson AT, Pusztai L, and Howard FM. Evaluation of Large Language Models as a Diagnostic Aid for Complex Medical Cases. Front Med. 2024 Jun 20; 11:1380148. doi: 10.3389/fmed.2024.1380148

3. Wang X, Ye H, Zhang S, Yang M, and Wang X. Evaluation of the Performance of Three Large Language Models in Clinical Decision Support: A Comparative Study Based on Actual Cases. J Med Syst. 2025 Feb 14; 49:23. doi: 10.1007/s10916-025-02152-9

4. Yelin D, Shirin N, Harris I, Peretz Y, Yahav D, Schwartz E, Leshem E, and Margalit I. Performance of ChatGPT-4o in the Diagnostic Workup of Fever among Returning Travellers Requiring Hospitalization: A Validation Study. Journal of Travel Medicine. 2025 Apr 25; 32:taaf005. doi: 10.1093/jtm/taaf005

5. Maillard A, Micheli G, Lefevre L, Guyonnet C, Poyart C, Canouï E, Belan M, and Charlier C. Can Chatbot Artificial Intelligence Replace Infectious Diseases Physicians in the Management of Bloodstream Infections? A Prospective Cohort Study. Clinical Infectious Diseases. 2024 Apr 10; 78:825–32. doi: 10.1093/cid/ciad632

6. Goh E, Gallo R, Hom J, Strong E, Weng Y, Kerman H, Cool JA, Kanjee Z, Parsons AS, Ahuja N, Horvitz E, Yang D, Milstein A, Olson APJ, Rodman A, and Chen JH. Large Language Model Influence on Diagnostic Reasoning: A Randomized Clinical Trial. JAMA Netw Open. 2024 Oct 28; 7:e2440969. doi: 10.1001/jamanetworkopen.2024.40969

7. Hirosawa T, Kawamura R, Harada Y, Mizuta K, Tokumasu K, Kaji Y, Suzuki T, and Shimizu T. ChatGPT-Generated Differential Diagnosis Lists for Complex Case-Derived Clinical Vignettes: Diagnostic Accuracy Evaluation. JMIR Med Inform. 2023 Oct 9; 11:e48808. doi: 10.2196/48808. PMID: 37812468

8. Bhasuran B, Jin Q, Xie Y, Yang C, Hanna K, Costa J, Shavor C, Han W, Lu Z, and He Z. Preliminary Analysis of the Impact of Lab Results on Large Language Model Generated Differential Diagnoses. NPJ Digit Med. 2025 Mar 18; 8:166. doi: 10.1038/s41746-025-01556-8. PMID: 40102561

