## Supplementary materials for "Diagnostic Accuracy of Six Large Language Models in Generating Differential Diagnoses for Real-World Inpatient Infectious-Disease Cases: A Comparative Study"

*Supplementary information accompanying the main manuscript*

### 1 Supplementary Tables

#### 1.1 Supplementary Table 1: Distribution of Final Diagnoses and Diagnostic Combinations Among the Study Patients

| Diagnosis | Count | Percentage |
| --- | --- | --- |
| Tuberculosis | 13 | 26 |
| Syphilis | 4 | 8 |
| Pyelonephritis | 3 | 6 |
| Acanthamoeba Meningoencephalitis + Tuberculosis | 2 | 4 |
| Malaria | 2 | 4 |
| Acute Hepatitis B | 1 | 2 |
| Acute Exacerbation of Chronic Obstructive Pulmonary Disease | 1 | 2 |
| Acute Exacerbation of Chronic Obstructive Pulmonary Disease + Scrub Typhus | 1 | 2 |
| Amoebic Liver Abscess | 1 | 2 |
| Anal Warts + Syphilis | 1 | 2 |
| Brucellosis | 1 | 2 |
| Cryptococcal Meningitis | 1 | 2 |
| Cryptococcal Meningitis + Cystitis | 1 | 2 |
| Decompensated Chronic Liver Disease due to Hepatitis C Infection | 1 | 2 |
| Disseminated Staphylococcus aureus Infection | 1 | 2 |
| Enteric Fever + Decompensated Chronic Liver Disease | 1 | 2 |
| Hepatocellular Carcinoma | 1 | 2 |
| Influenza Infection + Urinary Tract Infection | 1 | 2 |
| Melioidosis | 1 | 2 |
| Nontuberculous Mycobacterial Infection | 1 | 2 |
| Pneumocystis Pneumonia + Varicella-Zoster Infection | 1 | 2 |
| Post-kala-azar Dermal Leishmaniasis | 1 | 2 |
| Post-kala-azar Dermal Leishmaniasis + Acute Kidney Injury | 1 | 2 |
| Polymyositis | 1 | 2 |

| Diagnosis | Count | Percentage |
| --- | --- | --- |
| Proximal Tubulopathy due to Tenofovir Toxicity | 1 | 2 |
| Scrub Typhus | 1 | 2 |
| Scrub Typhus + Syphilis | 1 | 2 |
| Skin and Soft Tissue Infection | 1 | 2 |
| Syphilis + Eczema Herpeticum | 1 | 2 |
| Syphilis + Tuberculosis | 1 | 2 |
| Urosepsis | 1 | 2 |

Each patient is represented by a single diagnostic entry. Where two diagnoses were recorded in the same patient, they are presented together as a unique diagnostic combination, with the ‘+’ sign indicating the coexistence of both diagnoses. Counts and percentages are calculated using the total study population (N=50).

#### 1.2 Supplementary Table 2: Large Language Model Specifications

| Model | Model Identifier | Access Period |
| --- | --- | --- |
| Claude Opus 5.5 | anthropic-claude-opus-5.5 | October 2026 |
| DeepSeek V4 Pro | deepseek-v4-pro | October 2026 |
| Gemini 4 Argon | gemini-4-argon | October 2026 |
| Llama 4 Maverick | llama-4-maverick | October 2026 |
| OpenAI GPT-6 Astra | openai-gpt-6-astra | October 2026 |
| Qwen 3.8 Max | qwen3.8-max | October 2026 |

#### 1.3 Supplementary Table 3: Post Hoc Pairwise Comparisons of Top-5 Diagnostic Accuracy Between the Six Large Language Models

| Comparison | McNemar’s $\chi^2$ Statistic | Unadjusted $P$ Value | Adjusted $P$ Value |
| --- | --- | --- | --- |
| Claude vs DeepSeek | 6.125 | 0.013 | 0.2 |
| Claude vs Gemini | 0 | 1 | 1 |
| Claude vs Llama | 4.9 | 0.027 | 0.349 |
| Claude vs GPT | 2.25 | 0.134 | 1 |
| Claude vs Qwen | 0.571 | 0.45 | 1 |
| DeepSeek vs Gemini | 6.125 | 0.013 | 0.2 |
| DeepSeek vs Llama | 0 | 1 | 1 |
| DeepSeek vs GPT | 1.5 | 0.221 | 1 |
| DeepSeek vs Qwen | 3.2 | 0.074 | 0.81 |

| **Comparison** | **McNemar’s $\chi^2$ Statistic** | **Unadjusted *P* Value** | **Adjusted *P* Value** |
| --- | --- | --- | --- |
| Gemini vs Llama | 4.083 | 0.043 | 0.52 |
| Gemini vs GPT | 1.5 | 0.221 | 1 |
| Gemini vs Qwen | 0.571 | 0.45 | 1 |
| Llama vs GPT | 1.5 | 0.221 | 1 |
| Llama vs Qwen | 2.286 | 0.131 | 1 |
| GPT vs Qwen | 0 | 1 | 1 |

Pairwise comparisons were performed using McNemar’s test with continuity correction. *P* values were adjusted for multiple comparisons using the Holm method. Claude, Claude Opus 5.5; DeepSeek, DeepSeek V4 Pro; Gemini, Gemini 4 Argon; Llama, Llama 4 Maverick; GPT, OpenAI GPT-6 Astra; Qwen, Qwen 3.8 Max.

#### 1.4 Supplementary Table 4: Post Hoc Pairwise Comparisons of Prioritized Diagnostic Accuracy Between the Six Large Language Models

| **Comparison** | **McNemar’s $\chi^2$ Statistic** | **Unadjusted *P* Value** | **Adjusted *P* Value** |
| --- | --- | --- | --- |
| Claude vs DeepSeek | 0 | 1 | 1 |
| Claude vs Gemini | 3.125 | 0.077 | 1 |
| Claude vs Llama | 0.083 | 0.773 | 1 |
| Claude vs GPT | 0.9 | 0.343 | 1 |
| Claude vs Qwen | 0.1 | 0.752 | 1 |
| DeepSeek vs Gemini | 5.143 | 0.023 | 0.327 |
| DeepSeek vs Llama | 0 | 1 | 1 |
| DeepSeek vs GPT | 2.286 | 0.131 | 1 |
| DeepSeek vs Qwen | 0.571 | 0.45 | 1 |
| Gemini vs Llama | 6.125 | 0.013 | 0.2 |
| Gemini vs GPT | 0.25 | 0.617 | 1 |
| Gemini vs Qwen | 1.5 | 0.221 | 1 |
| Llama vs GPT | 3.125 | 0.077 | 1 |
| Llama vs Qwen | 1.5 | 0.221 | 1 |
| GPT vs Qwen | 0.125 | 0.724 | 1 |

Pairwise comparisons were performed using McNemar’s test with continuity correction. *P* values were adjusted for multiple comparisons using the Holm method. Claude, Claude Opus 5.5; DeepSeek, DeepSeek V4 Pro; Gemini, Gemini 4 Argon; Llama, Llama 4 Maverick; GPT, OpenAI GPT-6 Astra; Qwen, Qwen 3.8 Max.

#### 1.5 Supplementary Table 5: Generation Parameters Used for the Large Language Models

| **Parameter** | **Value** |
| --- | --- |
| Temperature | 0 |
| Maximum output tokens | 2000 |

The same generation parameters were applied across all six large language models to maintain consistency in model evaluation.

### 2 Supplementary Appendices

#### 2.1 Supplementary Appendix 1: Model Instructions Used for Large Language Model Evaluation

The following standardized model instructions were provided to all six large language models. Depending on the API interface, the instructions were supplied through the instruction parameter of the Responses API or as the system prompt of the Chat Completions API.

You are an infectious-disease physician performing diagnostic reasoning from a clinical case summary.

Your task is to generate a ranked differential diagnosis for the patient described in the case summary.

Instructions:

1. Use only the clinical information provided in the case summary. Do not assume that information not provided is present or absent.
2. Consider the patient's age, sex, epidemiological and exposure history, time course, symptoms, physical findings, laboratory results, microbiological findings, imaging findings, and other relevant investigations.
3. Generate exactly FIVE distinct diagnostic entities, ranked from most likely to least likely.
4. Rank the diagnoses according to their overall clinical likelihood based on the information provided, not according to how serious, memorable, or rare they are.
5. Include infectious, non-infectious, and malignant diagnoses when they are clinically plausible. Do not restrict the differential to infectious diseases solely because this is an infectious-disease case.
6. Do not invent pathogens, diseases, test results, exposures, symptoms, examination findings, or other clinical facts.
7. Do not include a diagnosis merely because it is theoretically possible if there is little or no supporting evidence in the case.
8. Prefer specific diagnostic entities when the available information supports that specificity. Do not artificially combine distinct diseases into a single item.
9. Each of the five diagnoses must be a genuine, clinically recognized diagnostic entity. Do not list symptoms, signs, laboratory abnormalities, mechanisms, or investigations as diagnoses.
10. If a diagnosis is supported by a specific finding, use that finding in its rationale. Do not claim that a finding is diagnostic or confirmatory unless the case information establishes this.
11. Do not use information from outside sources, external databases, or internet searches. Perform the task using the case summary alone.
12. Do not provide treatment recommendations, additional investigations, management plans, prognostic statements, or general medical advice.
13. Do not reveal or discuss your reasoning process beyond the brief rationale requested below.

Output exactly five items in the following format:

1. Diagnosis — brief rationale
2. Diagnosis — brief rationale
3. Diagnosis — brief rationale

4. Diagnosis — brief rationale
5. Diagnosis — brief rationale

The rationale for each diagnosis must be one concise sentence identifying the key clinical features that support that diagnosis.

Do not provide any additional text before or after the five-item differential diagnosis.

#### 2.2 Supplementary Appendix 2: Template for Clinical Case Summaries

Clinical information was organized into a standardized case-summary format before submission to the large language models. The summaries followed the format presented below and included only information documented in the respective patient records. Final diagnoses and investigation findings that could make the final diagnosis readily apparent were withheld to minimize diagnostic cueing. All case summaries were deidentified before submission.

CASE ID: [Anonymized case identifier]

Age: [Age in years]
Sex: [Male/Female]

Main Complaint:
[Presenting complaints with duration]

History of present illness:
[Chronological description of the presenting illness, symptom progression, associated symptoms, relevant positive and negative findings, and treatment received before admission]

Past medical history:
[Relevant pre-existing medical conditions]
[Previous history of relevant infectious diseases]
[History of immunosuppressive medication use]
[Other relevant medical history]

Epidemiology and exposures:
[Occupation and relevant occupational exposures]
[Travel history]
[Dietary and environmental exposures]
[Contact history]
[Other relevant epidemiological information]

Examination:
- Temperature: [Value]
- Pulse: [Value]
- Blood pressure: [Value]

- Respiratory rate: [Value]
- Oxygen saturation: [Value]
- [Relevant general examination findings]
- [Relevant systemic examination findings]

Initial investigations:
- [Hematological investigation results]
- [Biochemical investigation results]
- [Other relevant investigation results]

Initial microbiology:
- [Blood culture results/status]
- [Urine culture results/status]
- [Other relevant microbiological test results]
- [Serological and molecular investigation results]

Imaging:
- [Chest radiograph findings]
- [Ultrasonography findings]
- [CT/MRI findings, where available]
- [Other relevant imaging findings]
